# Abnormal Grey Matter Volumes Associated with Pelvic Pain and Endometriosis: A Cross-Sectional and Pre-Post Surgery Longitudinal Voxel-Based Morphometric Study

**DOI:** 10.64898/2026.12.23.26369063

**Authors:** Miriam Szabo, Danielle Hewitt, Lisa Buck, Jennifer Brawn, Jesper Andersson, Katy Vincent, Gwenaelle Douaud

## Abstract

Endometriosis affects about 1 in 10 women of reproductive age and is frequently associated with a variety of often disabling pelvic pain symptoms. Despite its prevalence, the neurophysiological mechanisms underlying endometriosis-associated pain remain poorly understood. However, similarities with other forms of chronic pain are increasingly being recognised. Here we used Voxel-Based Morphometry to investigate grey matter (GM) volume in women with suspected (n=27) and confirmed (n=14) endometriosis. We aimed to determine (1) whether differences were present between women with pelvic pain and healthy controls matched for age and hormonal status (n=14), and (2) the impact of surgical intervention. Compared with controls, women with pelvic pain showed significantly higher GM in the anterior cingulate cortex, paracingulate gyrus, thalamus, and striatum. Additionally, in those with confirmed endometriosis, significantly lower GM was seen in the cerebellum (Lobule XI), and bilaterally in the hippocampus and parahippocampal gyrus. Longitudinal analysis of a subgroup of patients who returned for a second scan ≥6 months post-surgery (n = 13) revealed significant GM decreases compared with the pre-surgery scans, many of which overlapped with regions that had previously shown higher GM compared with controls. We observed no significant correlations between GM volume and a variety of clinical variables either at baseline or comparing pre- and post-surgery. These findings provide further evidence supporting similarities in brain structure between those with endometriosis-associated pain and other chronic pain conditions. Importantly, they suggest these changes may be dynamic, potentially representing a consequence and not the cause of the pain experience.

## 1. Introduction

Endometriosis is a common disease, affecting approximately 1 in 10 of those born female. It is characterised by the growth of endometrial tissue outside the uterine cavity (lesions), which is associated with both inflammation and fibrosis [64]. Endometriosis is associated with a variety of life-impacting pelvic pain symptoms, including dysmenorrhoea (pain with menstruation), non-cyclical pain, dyspareunia (pain during sexual intercourse), and infertility. Current lesion-focussed treatment guidelines (either surgical excision or hormonal suppression) [6,9] leave between 30–50% with persistent or recurrent pain [6,10].

We are increasingly aware of the similarities between endometriosis-associated pain and other chronic pain conditions. These include a mismatch between burden of peripheral pathology and pain experience (symptoms do not correlate with either the extent, or location of disease found at diagnostic laparoscopy [3,21,52,59]); associated psychological distress and reduced quality of life [23,28,43]; and dysregulation throughout the pain modulatory system, from the peripheral neuronal environment and spinal cord to brain [4,5,17,35]. It is now well established that people with chronic pain, including lower back pain, migraine and fibromyalgia, exhibit differences in brain structure, specifically grey matter (GM) volume compared with pain-free controls. These volumetric abnormalities consistently occur in key regions of the pain modulatory system, such as the thalamus, areas of the cingulate cortex, primary somatosensory cortex, putamen, and insula [15,25,33,47,50,53]. Interestingly, for two conditions where surgery is considered a component of clinical management (hip replacement surgery for hip osteoarthritis, microsurgical lumbar discectomy for lumbar disc herniation), changes in GM seemed to partly reverse pre-surgery structural abnormalities, and, in some cases, normalise them [25,37,50]. These findings suggest that the GM changes are (at least in part) the consequence of pain rather than the cause and, importantly, that volumetric differences between those with and without pain are dynamic, and potentially reversible.

However, the relationship between endometriosis and brain structure has been relatively understudied, with only two cross-sectional studies to date [4,40]. Both studies demonstrate GM differences between those with pelvic pain (with or without endometriosis) and pain-free controls. Interestingly, As-Sanie and colleagues also demonstrated that those with diagnosed endometriosis, but no pain, had higher GM volume in a brain region, that plays an important role in pain modulation. Importantly, this highlights that brain volume may contribute to a differing pain experience, rather than just be the consequence of repeated episodes of pain. Despite surgery remaining a mainstay of the management of endometriosis-associated pain [30], no longitudinal studies have explored whether structural brain abnormalities in endometriosis are reversible with treatment.

We sought to investigate the impact that surgical intervention has on GM volume, and the extent to which this relates to changes in symptomatology. We thus undertook a study in women undergoing their first surgery to diagnose and treat presumed endometriosis. We firstly aimed to cross-sectionally investigate, before surgery, differences in GM volume between pain-free controls and those with chronic pelvic pain, and their relationship to clinical variables. Secondly, we aimed to explore whether, after surgical intervention, changes in GM volume might partially reverse pre-existing GM differences.

## 2. Methods

### 2.1. Participants

Ethical approval was obtained for this study from the South Central (Oxford B) Research Ethics Committee (Ref number 12/SC/0371).

A total of 28 women with chronic pelvic pain and a clinically high suspicion of endometriosis scheduled for their first surgical treatment were included in this study. Participants had to meet the following criteria: 1) non-menstrual pelvic/lower abdominal/back pain with a mean Numerical Rating Scale (NRS) pain score of ≥4 on days when the pain was present, 2) strong clinical suspicion of endometriosis or a previous surgical diagnosis of endometriosis where no treatment was undertaken, 3) decision already made by treating clinician to schedule for surgical treatment. Additionally, the following exclusion criteria were applied: 1) contraindication to MRI scan i.e., metallic implants, stents, clips, etc., 2) currently using, or used within the last month, drugs that may influence the central nervous system e.g., anti-epileptic medication or sleeping pills, 3) previous surgical treatment of endometriosis, 4) pregnancy.

Fourteen control women were also recruited with no history of chronic pain including dysmenorrhoea and the same exclusion criteria as for the pelvic pain participants. All participants in the study had to be aged 18 years or above, MRI compatible, fluent in English and willing and able to give informed consent for participation in the study.

### 2.2. Study Design

Participants in the clinical cohort attended for brain imaging including T1-weighted high-resolution structural scans and questionnaire completion .prior to their planned surgery. Follow-up questionnaires were then completed at 6 weeks, 3 months and 6 months post-surgery. At their fourth, 6-month visit, a second MRI scan was performed for any participant who was still MRI compatible (for this cohort, the predominant exclusion at this timepoint was pregnancy), and was happy to undertake a further scan session.

The control participants attended for a single visit during which they underwent a brain imaging session (as for the clinical cohort) and completed a shortened version of the questionnaire, which did not include the clinical and surgery-relevant questions.

Participants were scanned on twin Siemens 3T MAGNETOM Verio scanners at the Oxford Centre for Functional MRI of the Brain (FMRIB) and later at the Oxford Acute Vascular Imaging Centre (AVIC).

As would be expected, despite a high clinical suspicion of endometriosis, not all of the clinical cohort had endometriosis lesions identified at surgery. To take this into account, we ran a number of separate analyses:

#### Cross-sectional analyses

a. all clinical participants with a usable first visit scan (“suspected endometriosis”, n=27) were compared to controls (n=14),
b. a subgroup of participants with confirmed endometriosis (n=14), matched to healthy controls for age and hormonal status.

#### Longitudinal analysis

a. all clinical participants who had both a usable baseline and follow-up scan were compared between these two timepoints (n=13).

Previously published literature has suggested that both the menstrual cycle phase and the use of exogenous hormones (e.g. for contraception or menopausal hormone replacement therapy) influences GM volume [12]. Therefore, in addition to other demographic comparisons, we also compared the hormonal status across all three groups (suspected endometriosis, confirmed endometriosis, and control). We did so by 1) checking the frequency of hormonal and nonhormonal users; 2) among the nonhormonal users, comparing the menstrual phase; and 3) among the hormonal users, comparing the frequency of 4 categories of contraceptives: combined oral contraceptive pill, progesterone only pill, implant, or intrauterine device. For the nonhormonal users, we used an established approach [49], taking information about their cycle length and current cycle day from the presurgical reports to determine their menstrual phase, with days 1-7 defined as the "menstrual phase”, days 8-14 as "follicular phase" and days 15+ as “luteal phase”, later adjusted for reported cycle length. If a range of days was used to denote cycle length, the mean of that range was calculated and used to determine the menstrual phase.

### 2.3. Questionnaire measures

During their visits, participants were asked to complete questionnaires containing a variety of validated tools to assess (where relevant) their clinical pain experience and other variables relevant to the perception of pain and to the response to treatment (aligning with IMMPACT recommendations) [20].

At baseline (visit 1), all participants completed a number of 11-point numerical rating scale (NRS) [27], anchored with 0 no pain and 10 worst pain imaginable. These were used to assess: current pain, i.e. at the time of questionnaire completion (the day of MRI scanning); average and strongest pain in the last 4 weeks; cyclical and non-cyclical pain; and pain with specific activities: dysuria (urination), dyschezia (defaecation), and dyspareunia (sexual intercourse). Measures of psychological wellbeing and pain-related worry were also collected. Specifically these were: the Beck Depression Inventory, a 21-item scale evaluating symptoms of depression and negative thoughts [8]; the State-Trait Anxiety Inventory [55,56], which assesses both temporary state anxiety that is situation-dependent and trait anxiety that is situation-independent and speaks to an underlying tendency to worry; and the Pain Catastrophizing Scale [57], a 13-item scale that measures the tendency to magnify threat level of pain and a low sense of locus of control over one’s pain.

All clinical participants also completed more detailed assessments relevant to their pain. These included assessment of the nature of their pain with both the painDETECT questionnaire [22,39], a screening tool used to identify features of neuropathic pain, and the short form McGill Pain Questionnaire [42], which gives both affective and sensory sub-scales. Attention to pain was assessed with the Pain Vigilance and Awareness Questionnaire (PVAQ) [41]. The Short Form-8 (SF-8), where higher scores indicated better general health [61], was used to capture an overall assessment of quality of life, without being overly burdensome for participants to complete. For clarity and to facilitate pre- and post-surgical comparisons and subsequent PCA analysis, results are presented as raw scores in tables, rather than converted T-scores as these are primarily intended for benchmarking against population norms, which was not the focus of this study.

We also assessed participants’ feelings about their upcoming surgery using a 21-point NRS, anchored at –10 for ‘completely negative,’ 0 for ‘indifferent,’ and +10 for ‘completely positive.’ The same scale was subsequently used to evaluate the perceived effect of the surgery.

### 2.4. Brain imaging

#### 2.4.1. Acquisition

All participants were scanned on twin 3T SIEMENS MAGNETOM Verio scanners. Twelve of the patients with suspected endometriosis were scanned at the FMRIB centre and the remainder, including controls, were scanned at AVIC using the exact same protocol.

For the purpose of this study, we focussed on structural imaging. All participants were scanned with a whole-brain T1-weighted sequence with a 32-channel head coil, with the following scanning parameters: matrix 174 x 192 x 192., voxel size: 1.0×1.0×1.0 mm, TE = 4.7 ms, TR = 2040 ms, flip angle α = 8°.

#### 2.4.2. Voxel-based morphometry (VBM)

The difference in GM volume between patients and controls from the first visit was compared using the optimised voxel-based morphometry (VBM) protocol [2,19,24] using the FSL software library (www.fmrib.ox.ac.uk/fsl). M.S. manually reviewed and quality-checked each scan. Any concerns raised about a scan’s quality were assessed by G.D. During this step, one baseline scan was visually deemed of too low quality to use in further analysis (motion). An other another scan was identified as an outlier in the longitudinal cohort based on an analysis of normalized GM values extracted from three large regions: the cerebellum, bilateral frontal lobes, and parietal lobes. In all regions, this scan’s values deviated by >2σ compared with the distribution of normalized values from the other scans. This left 27 patients for the suspected endometriosis group who could be included in cross-sectional analyses. Of these, 13 patients received pre- and post-surgical scans that could be used for longitudinal analyses. All scans underwent VBM pre-processing in FSL: brain extraction using BET [54] and then segmentation into GM, white matter, and cerebral spinal fluid using FAST [63].

As we had two partly overlapping patient groups (suspected and confirmed endometriosis), we created two separate study-specific, symmetric GM templates for each cross-sectional group comparison with controls. In the confirmed endometriosis group, all 14 patients that were comparable in hormonal status and age to the controls were used to create a study specific template that was balanced with the 14 controls. In the suspected endometriosis group, we had more patients (n=27) than controls (n=14), so 14 patients were chosen randomly from the entire patient group and then used to create a balanced template.

In both the suspected and confirmed endometriosis group comparisons to controls, after non-linearly registering all the GM individual maps to the respective templates, the last step was a “modulation”, i.e. a compensation for the local enlargement or contraction that occurs due to the nonlinear registration [24]. A final step added smoothing to the resulting modulated GM volume images using an isotropic Gaussian kernel in our study with a sigma size of 3 mm.

For the longitudinal analysis, all pre- and post-surgery scans for the 13 patients were non-linearly registered to a study-specific unbiased template, which was created using all pre- and post-surgery scans. The within-patient GM difference maps between baseline and follow-up scans were calculated, and these images were then smoothed with a Gaussian kernel with a sigma of 3 mm.

### 2.5. Statistical analysis

#### 2.5.1. Demographic and questionnaire measures

All clinical and demographic data were analysed with IBM SPSS Statistics, version 26 (IBM Corp., Armonk, N.Y., USA), checked for normality by using the Shapiro-Wilk’s test (p < 0.05). Normally distributed variables were compared across groups (suspected endometriosis, confirmed endometriosis and controls) using an independent t-test, and non-normally distributed variables using the Mann-Whitney U-test. All categorical data were compared between the controls and the patient groups by employing a Chi-2-squared test, or a Fisher-Freeman-Halton Exact Test as appropriate. For the longitudinal group, pre- and post-surgical questionnaire scores were checked for a normal distribution as described above, and scores were compared (pre- minus post-surgery) using a paired samples t-test, or a Wilcoxon signed rank test.

#### 2.5.2. Imaging data

##### 2.5.2.1 Cross-sectional VBM analyses

We used the general linear model (GLM) and employed a permutation-based nonparametric inference (with 5,000 permutations) using the randomise tool available in FSL (https://fsl.fmrib.ox.ac.uk/fsl/fslwiki/Randomise) [45]. The suspected and confirmed endometriosis groups were compared separately with the control group using two-sample unpaired t-tests. Scanner location and age were used as covariates of no interest for both group comparisons. Results were corrected for multiple comparisons across voxels using a cluster-based threshold of uncorrected p < 0.05 (corresponding to a t-value of 1.690 for the suspected endometriosis group and 1.685 for the confirmed endometriosis group).

##### 2.5.2.2 Longitudinal VBM-analysis

To assess the changes between pre- and post-surgery scans (pre- minus post-surgery), we used the template with scans from both the pre-surgical and post-surgical visits, and permutation testing with 5,000 permutations to run a one-sample t-test. Scanner location was added as a covariate of no interest; we modelled scanner location as three separate variables considering whether participants had been scanned at FMRIB twice, FMRIB and AVIC, or twice at AVIC. In addition, we also controlled for age at the first scan. Results were corrected for multiple comparisons across voxels using a cluster-based threshold of uncorrected p-value = 0.05 (corresponding to a t-value of 1.750).

### 2.6. Principal component analysis

As many questionnaire measures were collinear and shared information value, we used a principal component analysis (PCA) to reduce the data in the clinical groups. For the cross-sectional analyses on the suspected and confirmed endometriosis groups, PCA was carried out on the questionnaire items from the first visit. For the longitudinal patient subgroup, PCA was conducted on the differences between the first and last visits (pre- minus post-surgery). Missing values were replaced using mean imputation. To determine the number of components to use, the scree plot was examined, and we kept the component whose eigenvalue was above 1 [32].

Normalised GM values from the overall area of significant volumetric differences for each group comparison (cross-sectional or longitudinal) were extracted for the corresponding clinical group, and correlated using Spearman’s with factor scores generated in SPSS from the PCA. All correlation analyses were corrected for multiple comparisons using Bonferroni correction across the number of PCs. To help further interpretation, GM values were extracted from the overlap between the significant GM results from each analysis and pain-related regions of interest [13,29,47] identified using the Harvard-Oxford probabilistic cortical or subcortical atlas [38], and for the cerebellum and brainstem, the probabilistic atlas of the human cerebellum (using the non-linear registration method) [18] and Duvernoy’s Atlas of the Human Brain Stem and Cerebellum [44]. These included for the group comparisons (i) with the suspected endometriosis group: the anterior cingulate cortex, thalamus, putamen and caudate nucleus; (ii) with the confirmed endometriosis group: the anterior cingulate gyrus and paracingulate gyrus, cerebellum, hippocampus, parahippocampal gyrus and amygdala; and (iii) for the longitudinal analysis: the anterior cingulate cortex, thalamus, whole insula, anterior insula, and posterior insula. These regions were chosen due to their well-established role in the brain pain modulatory system and also showed strong overlap with our results.

Using a mask of all significant areas and the anatomically more precise regions of interest outlined above, post hoc correlations were conducted with the PCA results for the cross-sectional groups, as well as with the clinical and questionnaire variables showing significant changes between the first and second MRI visits, with improvements post-surgery in the longitudinal group.

## 3. Results

Participants underwent MRI scanning and completed questionnaires, on average, two weeks before surgery. Of the 28 patients with pelvic pain (suspected endometriosis group), 21 were found to have endometriosis lesions during diagnostic laparoscopy (confirmed endometriosis group). One participant in the confirmed endometriosis group was excluded due to a low-quality scan.

### 3.1. Suspected endometriosis analyses

#### 3.1.1. Participants’ demographics

There was no significant difference in the number of participants defined as either non-hormonal or hormonal users between the suspected endometriosis and control groups. Among the subgroup of hormonal users only, there was again no significant difference between the suspected endometriosis patients and the controls when comparing the type of contraceptives used. In the non-hormonal users, we found significant differences in the cycle phase between the suspected endometriosis and control groups (**Table 1**).

**Table 1:**
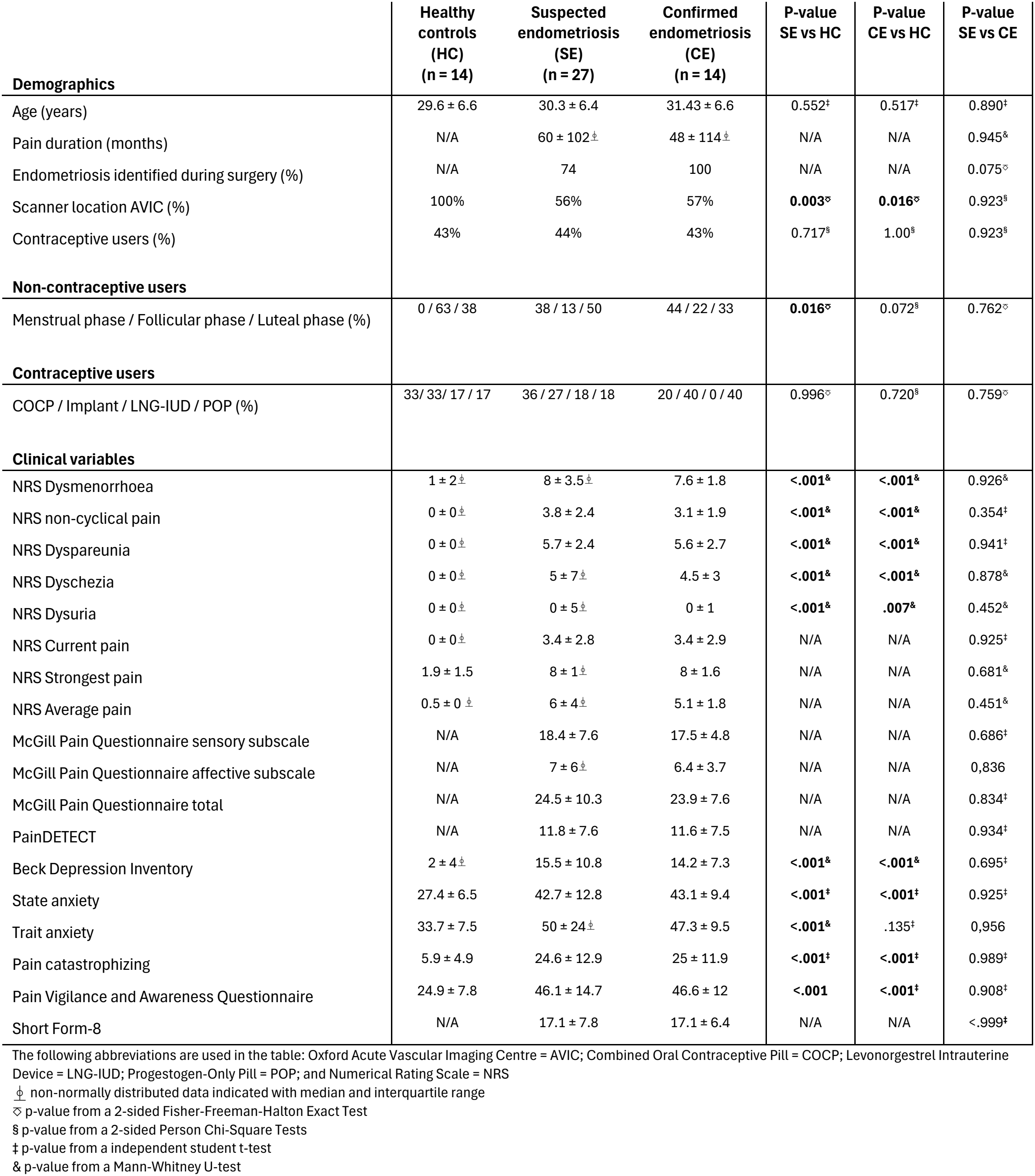
Participants’ demographics and clinical information.

| **Demographics** | **Healthy controls<br>(HC)<br>(n = 14)** | **Suspected endometriosis<br>(SE)<br>(n = 27)** | **Confirmed endometriosis<br>(CE)<br>(n = 14)** | **P-value<br>SE vs HC** | **P-value<br>CE vs HC** | **P-value<br>SE vs CE** |
|---|---|---|---|---|---|---|
| Age (years) | 29.6 ± 6.6 | 30.3 ± 6.4 | 31.43 ± 6.6 | 0.552<sup>‡</sup> | 0.517<sup>‡</sup> | 0.890<sup>‡</sup> |
| Pain duration (months) | N/A | 60 ± 102<sup>⏂</sup> | 48 ± 114<sup>⏂</sup> | N/A | N/A | 0.945<sup>&</sup> |
| Endometriosis identified during surgery (%) | N/A | 74 | 100 | N/A | N/A | 0.075<sup>⎏</sup> |
| Scanner location AVIC (%) | 100% | 56% | 57% | **0.003<sup>⎏</sup>** | **0.016<sup>⎏</sup>** | 0.923<sup>§</sup> |
| Contraceptive users (%) | 43% | 44% | 43% | 0.717<sup>§</sup> | 1.00<sup>§</sup> | 0.923<sup>§</sup> |
| **Non-contraceptive users** |  |  |  |  |  |  |
| Menstrual phase / Follicular phase / Luteal phase (%) | 0 / 63 / 38 | 38 / 13 / 50 | 44 / 22 / 33 | **0.016<sup>⎏</sup>** | 0.072<sup>§</sup> | 0.762<sup>⎏</sup> |
| **Contraceptive users** |  |  |  |  |  |  |
| COCP / Implant / LNG-IUD / POP (%) | 33/ 33/ 17 / 17 | 36 / 27 / 18 / 18 | 20 / 40 / 0 / 40 | 0.996<sup>⎏</sup> | 0.720<sup>§</sup> | 0.759<sup>⎏</sup> |
| **Clinical variables** |  |  |  |  |  |  |
| NRS Dysmenorrhoea | 1 ± 2<sup>⏂</sup> | 8 ± 3.5<sup>⏂</sup> | 7.6 ± 1.8 | **<.001<sup>&</sup>** | **<.001<sup>&</sup>** | 0.926<sup>&</sup> |
| NRS non-cyclical pain | 0 ± 0<sup>⏂</sup> | 3.8 ± 2.4 | 3.1 ± 1.9 | **<.001<sup>&</sup>** | **<.001<sup>&</sup>** | 0.354<sup>‡</sup> |
| NRS Dyspareunia | 0 ± 0<sup>⏂</sup> | 5.7 ± 2.4 | 5.6 ± 2.7 | **<.001<sup>&</sup>** | **<.001<sup>&</sup>** | 0.941<sup>‡</sup> |
| NRS Dyschezia | 0 ± 0<sup>⏂</sup> | 5 ± 7<sup>⏂</sup> | 4.5 ± 3 | **<.001<sup>&</sup>** | **<.001<sup>&</sup>** | 0.878<sup>&</sup> |
| NRS Dysuria | 0 ± 0<sup>⏂</sup> | 0 ± 5<sup>⏂</sup> | 0 ± 1 | **<.001<sup>&</sup>** | **.007<sup>&</sup>** | 0.452<sup>&</sup> |
| NRS Current pain | 0 ± 0<sup>⏂</sup> | 3.4 ± 2.8 | 3.4 ± 2.9 | N/A | N/A | 0.925<sup>‡</sup> |
| NRS Strongest pain | 1.9 ± 1.5 | 8 ± 1<sup>⏂</sup> | 8 ± 1.6 | N/A | N/A | 0.681<sup>&</sup> |
| NRS Average pain | 0.5 ± 0<sup>⏂</sup> | 6 ± 4<sup>⏂</sup> | 5.1 ± 1.8 | N/A | N/A | 0.451<sup>&</sup> |
| McGill Pain Questionnaire sensory subscale | N/A | 18.4 ± 7.6 | 17.5 ± 4.8 | N/A | N/A | 0.686<sup>‡</sup> |
| McGill Pain Questionnaire affective subscale | N/A | 7 ± 6<sup>⏂</sup> | 6.4 ± 3.7 | N/A | N/A | 0,836 |
| McGill Pain Questionnaire total | N/A | 24.5 ± 10.3 | 23.9 ± 7.6 | N/A | N/A | 0.834<sup>‡</sup> |
| PainDETECT | N/A | 11.8 ± 7.6 | 11.6 ± 7.5 | N/A | N/A | 0.934<sup>‡</sup> |
| Beck Depression Inventory | 2 ± 4<sup>⏂</sup> | 15.5 ± 10.8 | 14.2 ± 7.3 | **<.001<sup>&</sup>** | **<.001<sup>&</sup>** | 0.695<sup>‡</sup> |
| State anxiety | 27.4 ± 6.5 | 42.7 ± 12.8 | 43.1 ± 9.4 | **<.001<sup>‡</sup>** | **<.001<sup>‡</sup>** | 0.925<sup>‡</sup> |
| Trait anxiety | 33.7 ± 7.5 | 50 ± 24<sup>⏂</sup> | 47.3 ± 9.5 | **<.001<sup>&</sup>** | .135<sup>‡</sup> | 0,956 |
| Pain catastrophizing | 5.9 ± 4.9 | 24.6 ± 12.9 | 25 ± 11.9 | **<.001<sup>‡</sup>** | **<.001<sup>‡</sup>** | 0.989<sup>‡</sup> |
| Pain Vigilance and Awareness Questionnaire | 24.9 ± 7.8 | 46.1 ± 14.7 | 46.6 ± 12 | **<.001** | **<.001<sup>‡</sup>** | 0.908<sup>‡</sup> |
| Short Form-8 | N/A | 17.1 ± 7.8 | 17.1 ± 6.4 | N/A | N/A | <.999<sup>**‡**</sup> |

The following abbreviations are used in the table: Oxford Acute Vascular Imaging Centre = AVIC; Combined Oral Contraceptive Pill = COCP; Levonorgestrel Intrauterine Device = LNG-IUD; Progestogen-Only Pill = POP; and Numerical Rating Scale = NRS
⏂ non-normally distributed data indicated with median and interquartile range
⎏ p-value from a 2-sided Fisher-Freeman-Halton Exact Test
§ p-value from a 2-sided Person Chi-Square Tests
‡ p-value from a independent student t-test
& p-value from a Mann-Whitney U-test

#### 3.1.2. Voxel-based morphometry cross-sectional results between suspected endometriosis and control groups

There were multiple areas of significant differences between the suspected endometriosis group and controls (**Figure 1; Supplementary Figure 1**). In the patient cohort, higher GM volume was observed bilaterally in the thalamus, putamen, and caudate nucleus, as well as in the anterior cingulate cortex. Higher GM could also be seen in patients in the left precentral gyrus, left superior and middle frontal gyrus, and left frontal pole.

**Figure 1:**
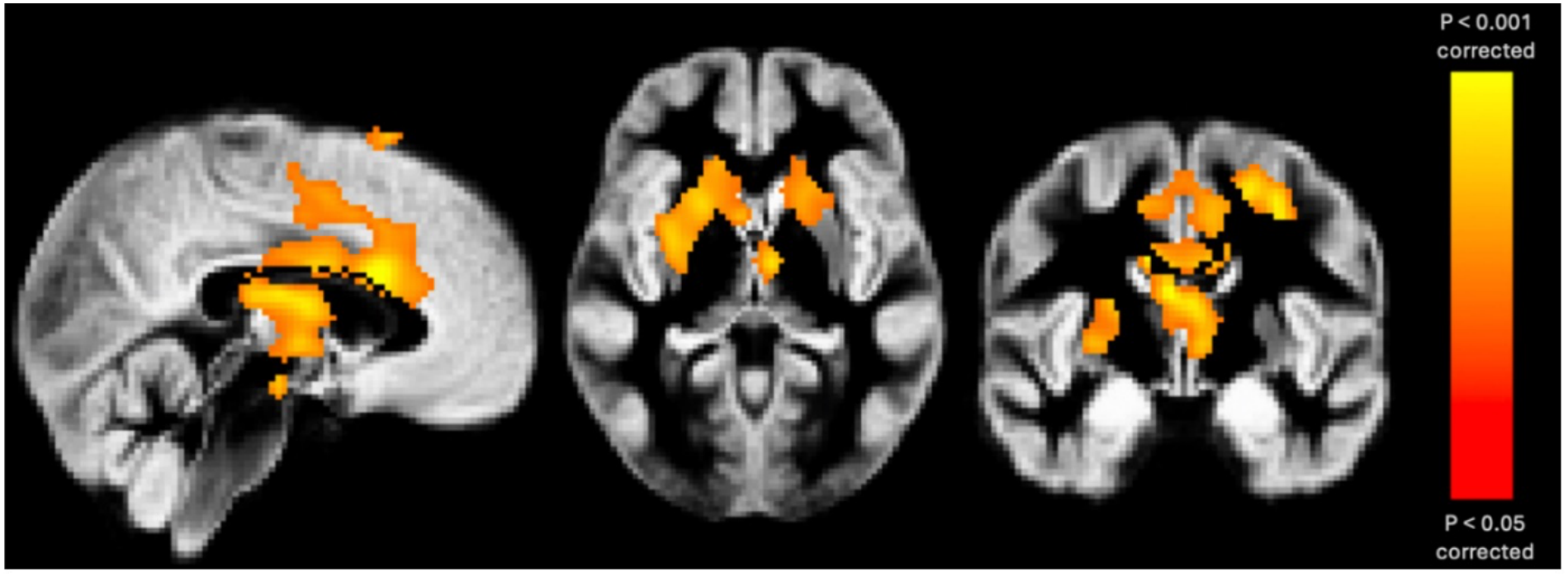
Significant results from the cross-sectional Voxel-based morphometry analysis between the suspected endometriosis group and controls. The red-yellow heat map denotes higher grey matter volume in patients, p<0.05 corrected for multiple comparisons (x=-4, y=-6, z=0). Radiological convention.

We also found a trend for lower GM volume in the patients (p-uncorrected<0.01), most notably in the cognitive and limbic parts of the bilateral cerebellum (crus II, lobules VIIb, VIIIa, VIIIb, IX and a small separate cluster in the vermis VI), as well as bilaterally in the hippocampus, and in the right parahippocampal gyrus (**Supplementary Figure 2**).

#### 3.1.3. Suspected endometriosis group PCA and post-hoc correlations with clinical and questionnaire scores

The first six principal components (PC) identified in the PCA of the clinical variables for the suspected endometriosis group explained a total of 82 % of the variance (**Table 2**).

**Table 2:**
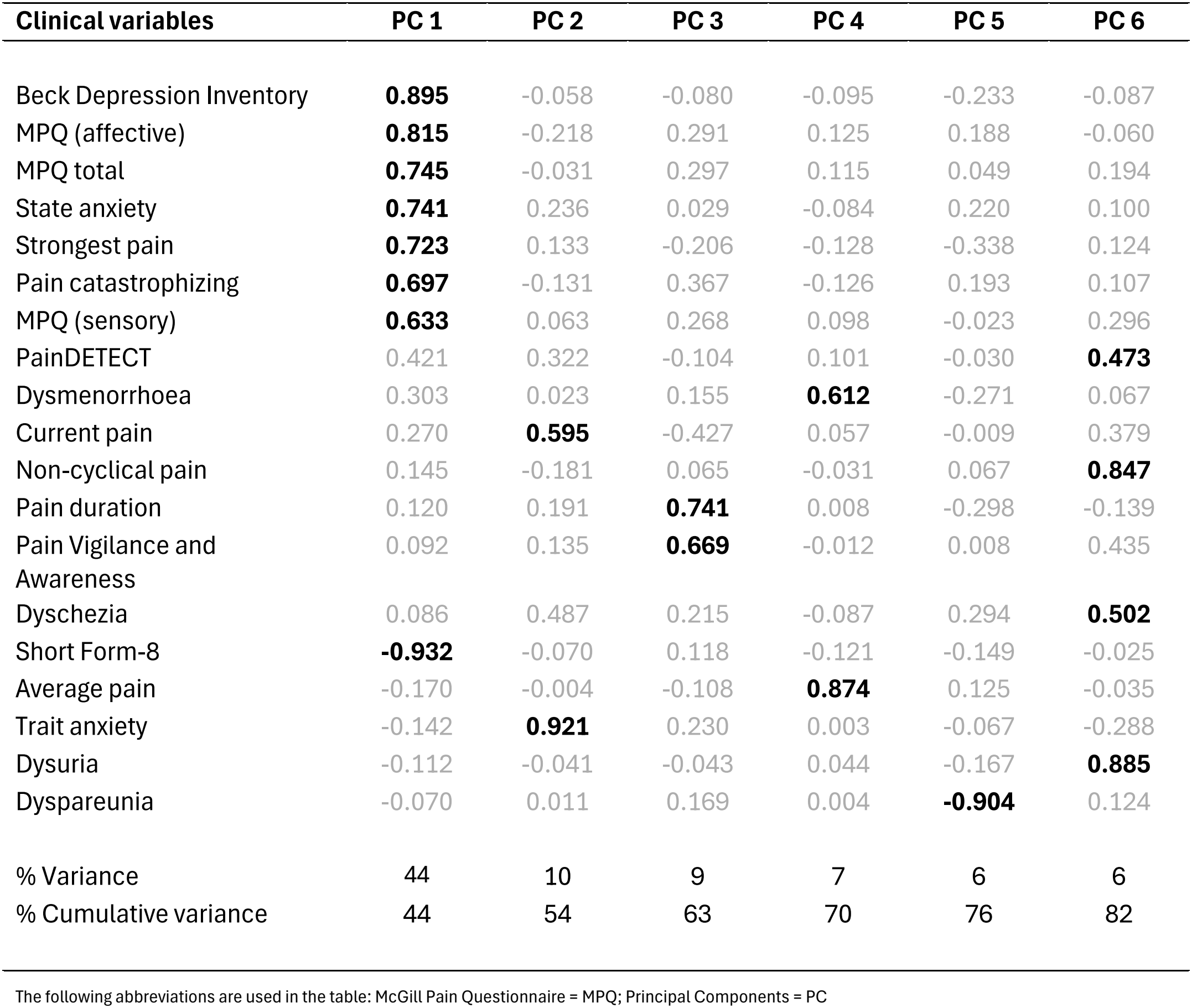
Weightings from the principal component analysis of the questionnaire scores from the suspected endometriosis group. The highest loadings for each component are in black (>0.5).

| **Clinical variables** | **PC 1** | **PC 2** | **PC 3** | **PC 4** | **PC 5** | **PC 6** |
|---|---|---|---|---|---|---|
| Beck Depression Inventory | **0.895** | -0.058 | -0.080 | -0.095 | -0.233 | -0.087 |
| MPQ (affective) | **0.815** | -0.218 | 0.291 | 0.125 | 0.188 | -0.060 |
| MPQ total | **0.745** | -0.031 | 0.297 | 0.115 | 0.049 | 0.194 |
| State anxiety | **0.741** | 0.236 | 0.029 | -0.084 | 0.220 | 0.100 |
| Strongest pain | **0.723** | 0.133 | -0.206 | -0.128 | -0.338 | 0.124 |
| Pain catastrophizing | **0.697** | -0.131 | 0.367 | -0.126 | 0.193 | 0.107 |
| MPQ (sensory) | **0.633** | 0.063 | 0.268 | 0.098 | -0.023 | 0.296 |
| PainDETECT | 0.421 | 0.322 | -0.104 | 0.101 | -0.030 | **0.473** |
| Dysmenorrhoea | 0.303 | 0.023 | 0.155 | **0.612** | -0.271 | 0.067 |
| Current pain | 0.270 | **0.595** | -0.427 | 0.057 | -0.009 | 0.379 |
| Non-cyclical pain | 0.145 | -0.181 | 0.065 | -0.031 | 0.067 | **0.847** |
| Pain duration | 0.120 | 0.191 | **0.741** | 0.008 | -0.298 | -0.139 |
| Pain Vigilance and Awareness | 0.092 | 0.135 | **0.669** | -0.012 | 0.008 | 0.435 |
| Dyschezia | 0.086 | 0.487 | 0.215 | -0.087 | 0.294 | **0.502** |
| Short Form-8 | **-0.932** | -0.070 | 0.118 | -0.121 | -0.149 | -0.025 |
| Average pain | -0.170 | -0.004 | -0.108 | **0.874** | 0.125 | -0.035 |
| Trait anxiety | -0.142 | **0.921** | 0.230 | 0.003 | -0.067 | -0.288 |
| Dysuria | -0.112 | -0.041 | -0.043 | 0.044 | -0.167 | **0.885** |
| Dyspareunia | -0.070 | 0.011 | 0.169 | 0.004 | **-0.904** | 0.124 |
| % Variance | 44 | 10 | 9 | 7 | 6 | 6 |
| % Cumulative variance | 44 | 54 | 63 | 70 | 76 | 82 |

The following abbreviations are used in the table: McGill Pain Questionnaire = MPQ; Principal Components = PC

PC 1, which explains the most variance, mainly consisted of correlated measures of pain (intensity and nature): NRS strongest pain, MPQ (sensory, affective and total); pain-related cognitions: pain catastrophising; as well as measures of mood (Beck depression inventory, state anxiety) and quality of life (QoL) (SF-8). This component also captured an inverse relationship between the SF-8 and all other clinical variables in this component, suggesting that worse pain and mental health are accompanied by worse QoL scores. PC 2 was mainly composed of the current pain rating and trait anxiety. PC 3 principally consisted of the duration of pain and pain vigilance; PCs 4-6 were driven by a combination of different pain scores, and did not include psychological or QoL measures.

When correlated with GM normalised volume extracted from significant ROIs, we found a trend for a positive correlation between PC 3 and the GM volume in the bilateral thalamus (r = 0.470, p = 0.013); this did not, however, survive Bonferroni correction (p>0.05/6 = 0.008) (**Supplementary Figure 3**). No other principal components were correlated with volumetric measures.

### 3.2. Confirmed endometriosis analyses

#### 3.2.1. Participants’ demographics

The confirmed endometriosis group were selected to be well-matched to the control group and thus as expected there was no significant difference in age, number/type of exogenous hormone users and menstrual phase for non-hormone users **(Table 1)**.

#### 3.2.2. Voxel-based morphometry cross-sectional results between confirmed endometriosis and control groups

We found significantly higher GM volume most prominently in the anterior cingulate cortex and extending into the paracingulate gyrus in the confirmed endometriosis subgroup compared with matched controls (**Figure 2; Supplementary Figure 4**). A small area of higher GM volume was found in the thalamus. These results are in line with those obtained in the suspected endometriosis group. In the confirmed endometriosis group, lower GM volume differences compared with the controls survived correction for multiple comparisons. These were most pronounced in a large cluster extending bilaterally in the cerebellum to lobules VIIb, VIIIa, VIIIb, and with a local maximum in lobules IX, tonsils, dentate nuclei, and unilaterally in the left crus I, bilaterally in the hippocampus and extending to parahippocampal gyrus, as well as in parts of the amygdala and medulla oblongata (mainly around the rostral ventromedial section). The spatial pattern of this result was similar to the trend observed in the suspected endometriosis group.

**Figure 2:**
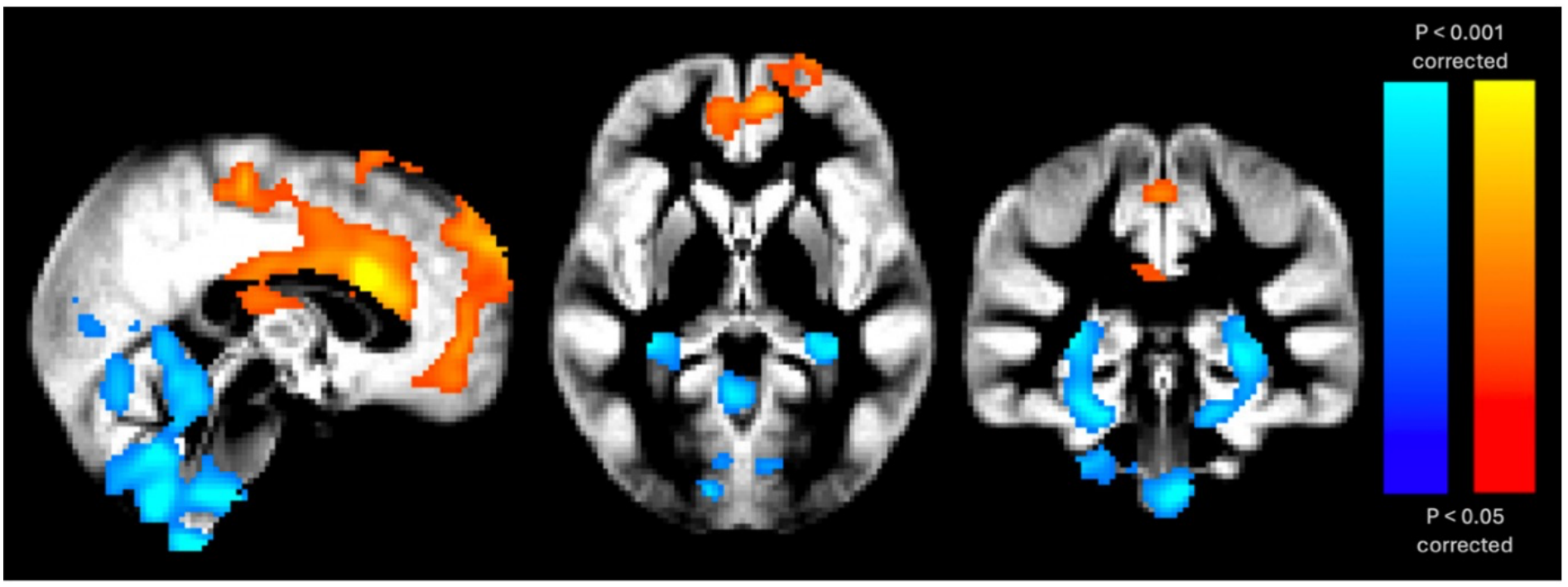
Results from the cross-sectional voxel-based morphometry analysis between the confirmed endometriosis group and controls. The red-yellow heat map denotes significant areas of higher grey matter volume in patients; blue heat map significant areas of lower grey matter in patients; p<0.05, corrected for multiple comparisons. Results displayed at coordinates x=-2, y=-34, z=0. Radiological convention.

#### 3.2.3. Confirmed endometriosis group PCA and post-hoc correlations with clinical and questionnaire scores

In the confirmed endometriosis group, the first six components identified in the PCA on the clinical variables explained a total of 88% of the variance (**Table 3**).

**Table 3:**
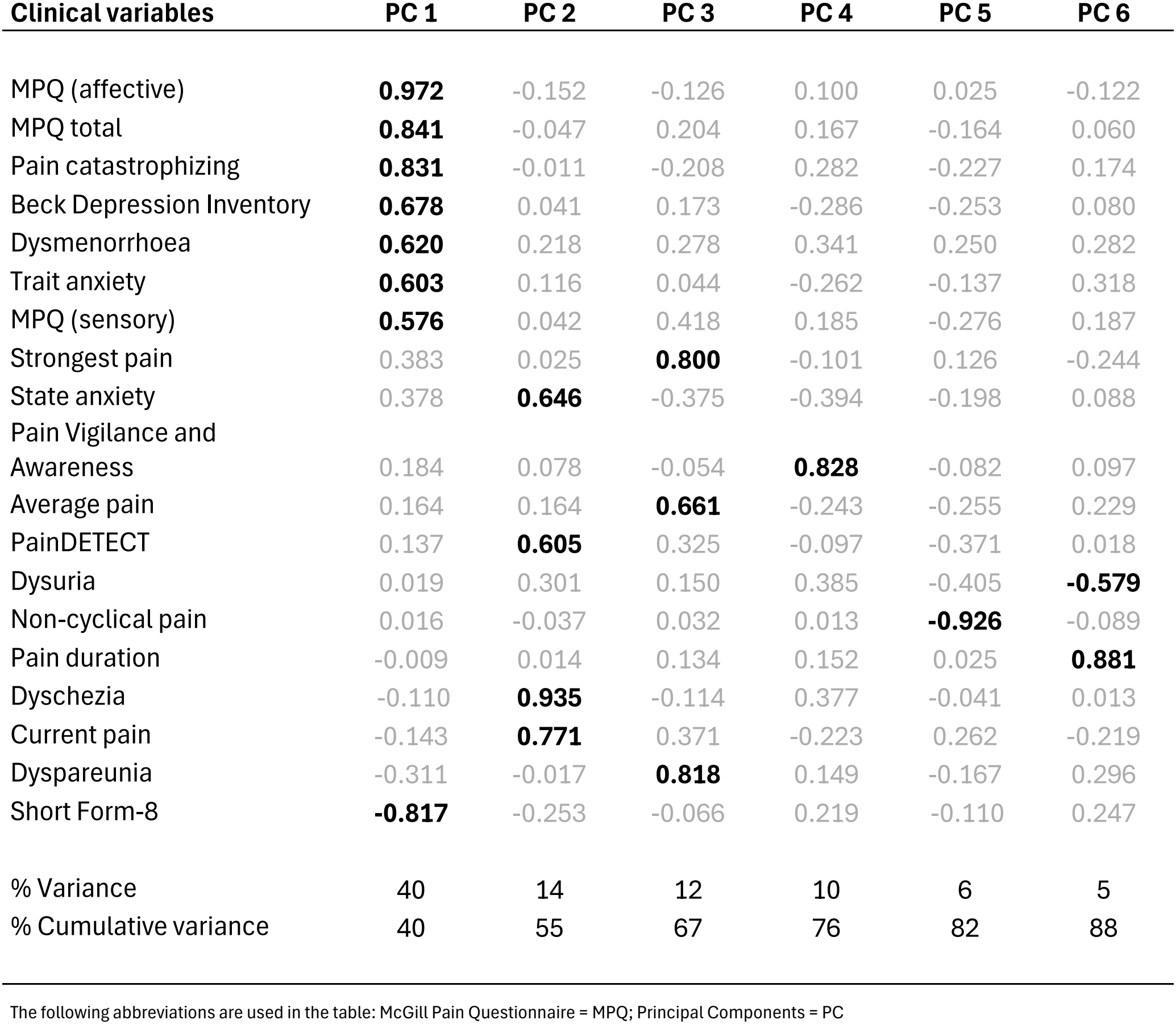
Weightings from the principal component analysis of questionnaire scores from the confirmed endometriosis group. The highest loadings for each component are in black (>0.5).

PC 1 mainly consisted of measures of pain: dysmenorrhoea NRS, MPQ (total, sensory, affective); pain-relevant cognitions: pain catastrophising; mood: depression, trait anxiety; and QoL: SF-8. The same inverse relationship between QoL score (SF-8) and other variables was seen in this cohort, as for the suspected endometriosis group. PC 2 was essentially composed of state anxiety, dyschezia NRS, current pain on the day of the MRI scan, and neuropathic pain score (painDETECT). PC 3 mainly consisted of NRS strongest pain, average pain, and dyspareunia; PC 4 of pain vigilance; PC 5 of non-cyclical pain; and PC 6 of pain duration and dysuria.

Using these PCs, we observed a trend towards a positive correlation between PC 6 and the normalised GM volume in the bilateral hippocampus/parahippocampal gyrus (r = 0.591, p = 0.026). This did not survive Bonferroni correction (p>0.05/6) (**Supplementary Figure 5**).

### 3.3. Longitudinal group analysis

#### 3.3.1. Participants’ demographics

Of the 13 patients included in the longitudinal analysis, 10 had endometriosis lesions identified at surgery and three had no identifiable lesions.

Comparing post-surgery measures to those collected before surgery, there was a trend towards reduction in NRS scores for dysmenorrhoea (p-uncorrected=0.006), and both strongest (p-uncorrected=0.007) and average (p-uncorrected=0.019) pain over the last 4 weeks. For all 3 of these measures, the magnitude of the reduction was greater than the previously defined minimal clinically important difference (MCID) for an 11-point NRS of pain intensity (>1) [20]. Both state anxiety (p-uncorrected=0.006) and trait anxiety (p-uncorrected=0.002) scores decreased between these two time points. Quality of life (QoL) scores also improved post-surgery (p-uncorrected=0.0009). At a group level there was no significant change in any of the other pain measures, depression or pain catastrophising scores (**Table 4**).

**Table 4:** Longitudinal Patient Group - Participants’ demographics and clinical information before and after planned surgery (corresponding to the first and fourth visits, respectively).

| **Demographics** | **All participants<br>Pre-surgery** | **All participants<br>post-surgery** | **All pre/post-surgery<br>P-value** |
|---|---|---|---|
| Age (years) | 34.3 ± 5.3 | N/A | N/A |
| Pain duration (months)<sup>◊</sup> | 24 ± 162 (4 - 252) | N/A | N/A |
| The interval between first and second MRI (days) | 259 ± 104<sup>◊</sup> (184 - 595) | N/A | N/A |
| Endometriosis identified during surgery (%) | N/A | 77 | N/A |
| Positivity about surgery | 7.0 ± 5.0<sup>◊</sup> (-5 - 10) | 5.8 ± 5.6<sup>◊</sup> (-9 - 10) | 0.939<sup>‡</sup> |
| **Clinical variables** |  |  |  |
| NRS Dysmenorrhoea | 7.8 ± 1.7 (5 - 10) | 4.6 ± 2.7 (0 - 10) | **0.006** |
| NRS non-cyclical pain | 3.4 ± 2.1 (0 - 7) | 2 ± 7<sup>◊</sup> (0 - 7) | 0.721<sup>‡</sup> |
| NRS Dyspareunia | 5.2 ± 2.7 (0 - 9) | 3.9 ± 2.8 (0 - 8) | 0.244 |
| NRS Dyschezia | 4.2 ± 3.1 (0 - 9) | 2.9 ± 6.5<sup>◊</sup> (0 - 7) | 0.109<sup>‡</sup> |
| NRS Dysuria | 0 ± 0.5<sup>◊</sup> (0 - 5) | 0 ± 1<sup>◊</sup> (0 - 6) | 0.157<sup>‡</sup> |
| NRS Current pain | 3.9 ± 2.5 (0 - 9) | 0 ± 5<sup>◊</sup> (0 - 8) | 0.053 |
| NRS Strongest pain | 8 ± 2<sup>◊</sup> (5 - 10) | 6.0 ± 3.1 (0 - 10) | **0.007<sup>‡</sup>** |
| NRS Average pain | 5.3 ± 1.8 (2 - 9) | 3.9 ± 2.8 (0 - 8) | **0.019** |
| McGill Pain Questionnaire sensory subscale | 19.0 ± 6.6 (9 - 29) | 13.9 ± 9.8 (0 - 28) | **0.046** |
| McGill Pain Questionnaire affective subscale | 5.9 ± 3.8 (0 - 11) | 4.5 ± 4.2 (0 - 12) | 0.203 |
| McGill Pain Questionnaire total | 24.9 ± 9.7 (9 - 37) | 18.4 ± 13.4 (0 - 38) | 0.061 |
| PainDETECT | 11.9 ± 7.6 (2 - 27) | 10.3 ± 9.1 (-1 - 27) | 0.450 |
| Beck depression inventory | 14.5 ± 7.9 (1 - 32) | 12.7 ± 9.9 (0 - 30) | 0.252 |
| State anxiety | 42.5 ± 11.3 (20 - 61) | 36.3 ± 11.4 (20 - 58) | **0.006** |
| Trait anxiety | 48.3 ± 12.3 (27 - 66) | 41.9 ± 13.8 (22 - 58) | **0.002** |
| Pain catastrophizing | 23.9 ± 13.0 (8 - 49) | 17.8 ± 15.9 (0 - 47) | 0.142 |
| Pain Vigilance and awareness questionnaire | 44.5 ± 12.0 (29 - 67) | 33.8 ± 15.9 (6 - 60) | 0.067 |
| Short Form-8 | 15.2 ± 7.0 (3 - 28) | 22.6 ± 7.8 (13 - 34) | **0.0009** |

◊= non-normally distributed data shown as median and Interquartile Range
() = min to max range
‡ p-value from a Wilcoxon signed rank test

It is important to note however that improvement in scores was not universal and some participants described their symptoms as worsening post-surgery. Whilst there was no change at a group level in the participants’ ratings of positivity about their surgery, examining individual ratings showed that six patients gave a more positive rating post-surgery, five patients gave a more negative rating, and two patients did not change their rating **(Table 4; Supplementary Table 1)**. There were improvements in some scores even for those who did not have endometriosis confirmed (and therefore treated) at surgery; however, the sample was too small (n=3) to say anything more about these participants **(Supplementary Table 1).**

#### 3.3.2. Voxel-based morphometry longitudinal results between pre- and post-surgery

There were significant areas of GM decrease in the anterior cingulate cortex, thalamus, putamen and caudate nucleus. There were also several clusters extending through several cortical areas, including mainly in the prefrontal cortex (Brodmann areas 8 and 9) (**Figure 3; Supplementary Figure 6**). In addition, GM decrease also extended into brain areas such as the insula, postcentral and inferior frontal gyrus (**Figure 3**).

**Figure 3:**
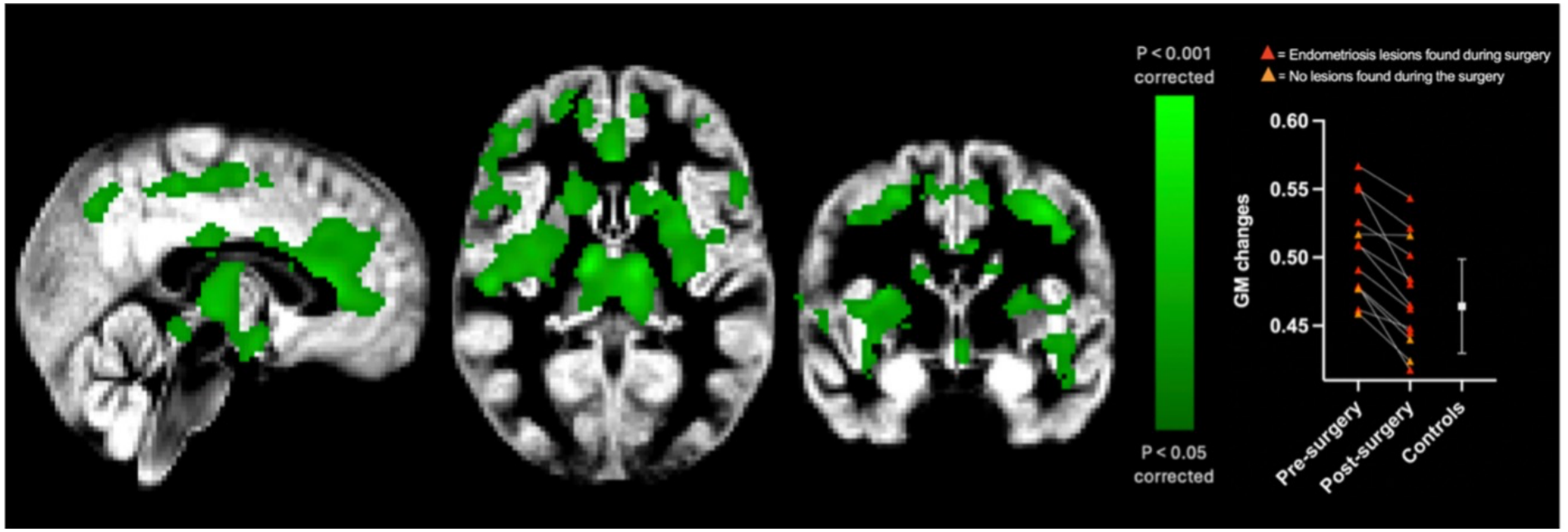
Significant results from the longitudinal voxel-based morphometry analysis comparing scans pre-and post-surgery in the patient group. Green heat map denotes areas of decreased grey matter (GM) post-surgery. Corrected for multiple comparisons at 0.05, displayed at coordinates x=-2, y=-2, z=6. Radiological convention. Main effect graph to the right: patients that had endometriosis lesions identified during surgery are in red, while those with no identifiable endometriosis lesions are in yellow. Controls GM in these regions of longitudinal change, is displayed as mean and standard derivation in pale grey.

Overlaying the significant changes wfiithin the endometriosis longitudinal subgroup with the cross-sectional group comparison between the suspected endometriosis and control groups showed a clear overlap: GM decrease post-surgery occurred mainly in areas that showed higher GM volume at pre-surgical baseline (**Figure 4**).

**Figure 4:**
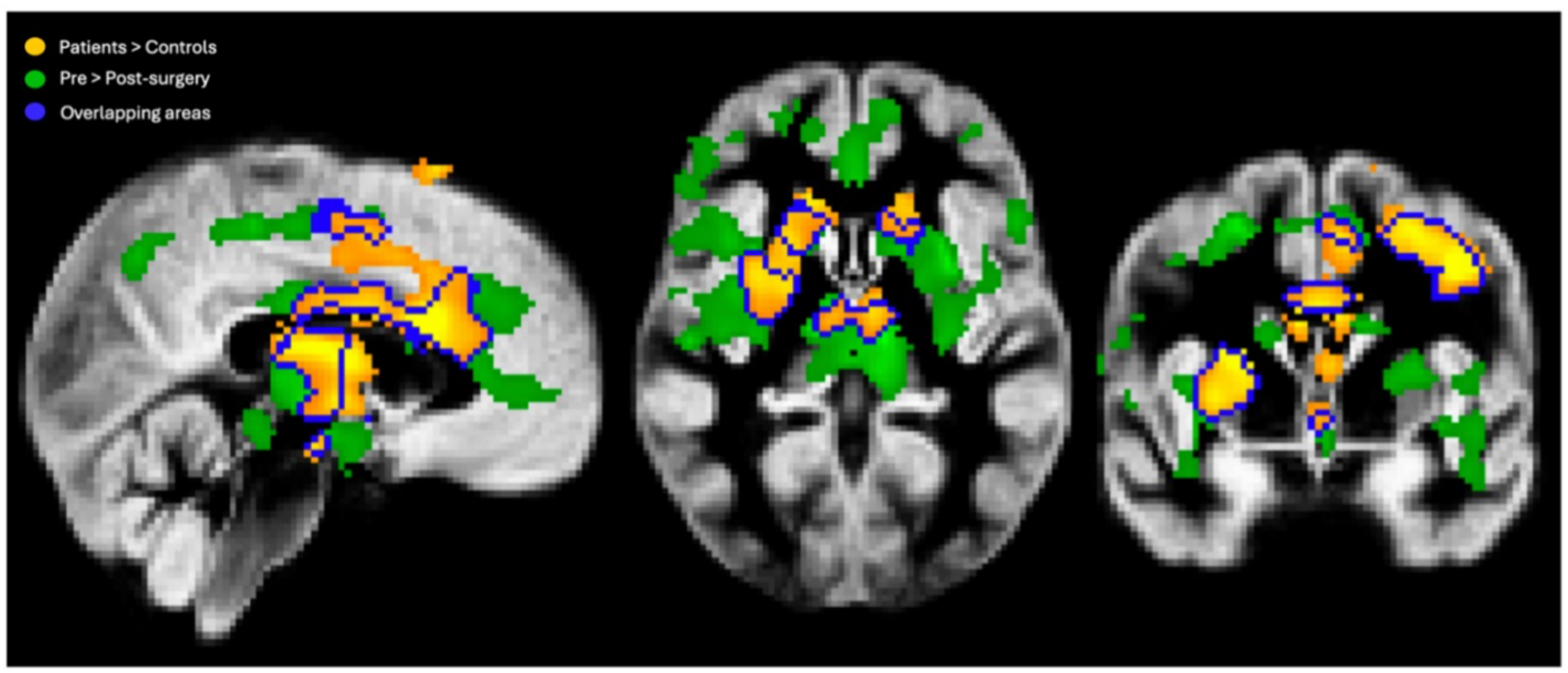
The brain regions found significantly decreased post-surgery overlap with areas showing higher grey matter (GM) volume at baseline, pre-surgery in the suspected endometriosis patients. Several areas whose volume was found to significantly decrease post-surgery in the longitudinal analysis (heat map in green) overlapped with regions of significantly higher GM in suspected endometriosis patients from the cross-sectional analysis (heat map in orange). The dark blue outlines denote these areas of overlap. Displayed at coordinates x=-4, y=0, z=4. Radiological convention.

In addition, some regions showed trends towards increased GM post-surgery (p-uncorrected<0.01). These trends spatially corresponded to brain regions that were significantly lower at baseline in the confirmed endometriosis group, including the hippocampus, parahippocampal gyrus, the rostral ventromedial medulla, and lobules IX and left crus I in the cerebellum (**Supplementary Figure 7**).

#### 3.3.3. Longitudinal PCA and post-hoc correlations with changes in clinical and questionnaire scores

In the longitudinal group, the differences between pre- and post-surgical questionnaire scores were used for the PCA analysis. The first five principal components (PCs) identified accounted for a cumulative total variance of 86% **(Table 5)**. PC1 primarily comprised of NRS Dysmenorrhoea, NRS strongest pain, MPQ (affective subscale), MPQ (total), pain vigilance and awareness, BDI, trait anxiety, and SF-8. With higher SF-8 scores denoting better health-related QoL, PC1 captured that improvements in pain and behavioural symptoms were associated with improvements in QoL. PC2 was mainly composed of current pain and the rating of positivity about surgery, with lower current pain levels associated with a more favourable view of the surgery. PC3 was primarily associated with the interval between the two scans and dysuria (although most patients, n=12, did not report severe dysuria symptoms and had NRS<4). PC4 included dyschezia, state anxiety, the painDETECT score (neuropathic pain). PC5 comprised of dyspareunia, average pain, and non-cyclical pain.

**Table 5:** Weightings from the principal component analysis of the changes in questionnaire scores between the pre-surgical (first) and post-surgical (fourth) visits in the longitudinal patient group. The highest loadings for each component are in black (>0.5).

| **Delta of clinical variables** | **PC 1** | **PC 2** | **PC 3** | **PC 4** | **PC 5** |
|---|---|---|---|---|---|
| Dysmenorrhoea | **0.914** | 0.321 | -0.126 | -0.027 | -0.073 |
| MPQ (affective) | **0.909** | -0.267 | 0.276 | 0.190 | -0.171 |
| Beck Depression Inventory | **0.781** | -0.088 | 0.027 | -0.056 | 0.235 |
| Trait anxiety | **0.723** | 0.018 | -0.244 | 0.128 | -0.029 |
| Strongest pain | **0.667** | 0.302 | -0.148 | 0.092 | 0.277 |
| MPQ (total) | **0.645** | -0.323 | 0.171 | 0.386 | 0.061 |
| Pain Vigilance and Awareness | **0.613** | -0.140 | -0.399 | -0.282 | 0.208 |
| MPQ (sensory) | 0.474 | -0.322 | 0.110 | 0.444 | 0.162 |
| Pain catastrophizing | 0.443 | -0.500 | -0.115 | -0.049 | 0.425 |
| Dyspareunia | 0.340 | -0.247 | -0.335 | -0.059 | **0.546** |
| Current pain | 0.147 | **0.683** | -0.136 | 0.211 | 0.448 |
| Interval between scans (days) | 0.147 | 0.079 | **-0.723** | 0.297 | 0.143 |
| Dysuria | 0.140 | 0.094 | **0.902** | -0.153 | 0.209 |
| Average pain | 0.124 | 0.177 | -0.104 | 0.138 | **0.829** |
| Dyschezia | 0.056 | 0.179 | -0.136 | **0.875** | -0.056 |
| PainDETECT | 0.047 | -0.455 | -0.188 | **0.656** | 0.253 |
| State anxiety | 0.008 | 0.086 | -0.123 | **0.830** | 0.167 |
| Positivity about surgery | -0.002 | **-0.926** | -0.116 | -0.040 | -0.073 |
| Non-cyclical pain | -0.170 | 0.082 | 0.300 | 0.145 | **0.899** |
| Short Form-8 | **-0.877** | 0.046 | -0.105 | -0.063 | -0.004 |
| % Variance | 48 | 15 | 9 | 8 | 5 |
| % Cumulative variance | 48 | 63 | 72 | 80 | 86 |

The following abbreviations are used in the table: McGill Pain Questionnaire = MPQ; Principal Components = PC

Post hoc, we found no significant correlations after Bonferroni correction between any of the PCs and significant regions of decreased GM post-surgery.

## 4. Discussion

IIn this study, we aimed to investigate grey matter (GM) characteristics in women scheduled for their first surgery for presumed endometriosis, relating these findings both to their symptomatology and to longitudinal changes after surgery. We have shown that women with chronic pelvic pain consistent with a diagnosis of endometriosis (n=27) have increased GM volume in a number of brain regions known to be involved in pain perception and modulation, including the thalamus, putamen, caudate nucleus and anterior cingulate cortex (ACC), when compared to pain-free controls. Examining a sub-group of those who were subsequently confirmed to have endometriosis (n=14), matched for both age and hormonal status to pain-free controls, we again found increases in GM volume including in the thalamus and ACC, and also identified decreased GM volume in the cerebellum, hippocampus, parahippocampal gyrus, amygdala and some relevant brainstem regions. Remarkably, when following our patient group up post-surgery, our longitudinal analysis demonstrated alterations in GM volume which overlapped with the regions showing marked changes versus pain-free controls in cross-sectional analyses at baseline. This suggests that GM abnormalities may partially normalise after surgical intervention.

### 4.1. Grey matter differences in cross-sectional group comparisons

The volumetric GM differences we identified comparing our patient cohorts to controls are in similar regions to those described in previous literature investigating other chronic pain conditions [53]. However, while these studies have predominantly shown lower GM volume, we found higher GM in a number of regions, including the thalamus and anterior cingulate cortex for both those with suspected and confirmed endometriosis (**Figures 1, 2**). Despite similarities between chronic pelvic pain and other chronic pain conditions [33,36], some features of chronic pelvic pain may contribute to these apparent discrepancies. For example, unlike many other types of chronic pain, chronic pelvic pain often starts in adolescence/young adulthood, is commonly intermittent (associated with menstruation or other functions such as defaecation or urination), and is not as frequently associated with opiate use, partly due to opiate impacts on bowel function [36]. In line with this, other intermittent forms of women’s pain such as provoked vulvodynia and dysmenorrhoea [51,58], have also been shown to be associated with higher GM volume than healthy controls.

Interestingly, even in those with confirmed endometriosis, our results differ from those in the limited literature on endometriosis and structural GM differences. Whilst many of the regions we identified overlap with those As-sanie and colleagues identified in women with endometriosis and pain, including the anterior/midcingulate cortex, thalamus, and putamen [4], they found lower volume in these regions. A possible explanation for these different findings is the characteristics of the patient cohorts, as all our patients were surgery naïve, while all those in the As-sanie study had prior surgery for endometriosis or chronic pelvic pain, and our cohort was on average 5 years older than theirs. The only other volumetric study in those with endometriosis did not reveal a difference between those with endometriosis-associated pain and healthy controls; however, their analysis focussed more on comparisons *within* the pelvic pain group, comparing those with and without endometriosis and exploring relationships with clinical parameters [40].

Of note, we did find areas of significantly lower GM volume in patients when we restricted our analyses to those with confirmed endometriosis **(Figure 2).** These included a widespread area of the cerebellum, with local maxima in the cognitive and limbic parts, in the hippocampus extending into the parahippocampal gyrus, and in the medulla oblongata in the brainstem. One explanation for the different findings between our confirmed and suspected endometriosis groups would be the closer matching of controls to patients for the confirmed endometriosis group, potentially removing some variance explained by age or hormonal factors. However, both As-sanie and Maulitz and colleagues [4,40] observed different patterns of volumetric differences in their explorations of women with chronic pelvic pain with and without endometriosis.

The regions of the cerebellum where we found lower volume in those with confirmed endometriosis **(Figure 2)** are highly connected to limbic and cognitive areas, notably to areas with significantly lower GM such as the hippocampus and parahippocampal gyrus [11]. Lobule IX of the cerebellum and the hippocampus are intrinsic parts of the default mode network, and functionally connected to its cortical areas [7,26]. Altered default mode network activity occurs during pain, potentially due to pain competing for attention with other functions [1]. Altered functional connectivity with the cerebellar parts of the default mode network has been observed in migraine [34,62], and relates to pain intensity in adolescents with varying levels of pain [31]. In addition, research shows that cognitive and limbic regions of the cerebellum may be particularly involved in visceral as opposed to somatic pain[14]. Many individuals with endometriosis describe visceral symptoms (dysmenorrhoea, dyschezia, etc.) even when lesions are located only on the pelvic peritoneum.

The extensive cluster, refered to in the previous paragraph, showing lower GM in the confirmed endometriosis group also included the medulla oblongata (rostral ventromedial medulla, RVM) **(Figure 2)**. This area of the brainstem holds an essential function in pain, particularly pain facilitation/inhibition [48]. Importantly, it is a region that may be critical for interactions between depression, stress, and chronic pain [46]. It is rich in sex steroid hormone receptors, and pain-related activation has been shown to relate to hormonal environment in healthy pain-free women [60]. Given the varying influences of hormones, stress and mood on endometriosis-associated pain, this observation is worthy of further exploration in future studies.

### 4.2. Changes following surgery

Despite the relatively limited evidence of benefit of surgical treatment for endometriosis-associated pain [6], at a group level the longitudinal cohort showed a trend towards improvements in their pain intensity scores post-surgery (for dysmenorrhoea, strongest and average pain). Given that many patient’s pain flares with menstruation, a reduction in dysmenorrhoea severity may have also driven the observed reduction in strongest pain intensity [16]. Additionally, patients experienced marked reductions in both state and trait anxiety, and an improvement in quality of life scores. However, not all patients described an improvement in symptoms, or a positive feeling about their surgery **(Table 4)**.

In previous studies of patients with hip osteoarthritis, curative/pain-reducing surgery induced a normalisation of GM volume in the regions initially showing abnormalities [25,50]. In our longitudinal cohort, we showed that surgery induced similar, normalising changes in GM, with volumes significantly reduced post-surgery, when they were higher than for pain-free controls pre-surgery, and vice versa (notably in the hippocampus and in the cerebellum, lobule IX and left crus I, at a trend level) **(Figures 4; Supplementary Figure 7)**. This highlights that normalisation of initially abnormal GM volumes occurs post-surgery regardless of whether region-specific pre-surgical differences were lower or higher GM volume compared with controls. Of note, two of the three patients with no identifiable endometriosis showed volumetric changes after surgery **(Figure 3; Supplementary Figure 6; Table 4; Supplementary Table 1)**. Therefore, dynamic changes in GM cannot simply be explained as an effect of removing the lesions through surgery, and successful intervention may include more than surgical treatment of endometriosis alone.

### 4.3. Limitations and future directions

A limitation of our study was its comparatively small cohort, particularly when subdividing on the presence or absence of endometriosis lesions, making any comparison between these two groups difficult. Although we originally aimed to explore the GM volume of those with endometriosis, we wanted a surgically naïve cohort. As it is frequently not possible to determine the presence of endometriosis from clinical history, examination and imaging alone due to the varied location and hormonal complexity of the disease, a subgroup without identified pathology was to be expected [4,40].

Additionally, the duration of follow-up was relatively short (∼8 months), and it is well-known that symptoms recur for many post-surgery with reoperations being common [64]. Future studies should therefore aim to replicate these findings in larger cohorts, both of confirmed endometriosis and chronic pelvic pain without lesions, with longer duration of follow-up to better understand the time-course and drivers of change. Given that other treatments are also effective for chronic pelvic pain (e.g. hormonal therapies), it would be interesting to understand the impact these therapeutic options might also have on GM volume.

### 4.4. Conclusion

In line with other work, our study confirms the presence of structural differences in patients with chronic pelvic pain with higher GM in the thalamus, and the anterior cingulate cortex extending into the paracingulate gyrus. We also found lower GM volume in the patients with confirmed endometriosis in the cognitive and limbic parts of the cerebellum, the hippocampus and parahippocampal gyrus. This is also, to our knowledge, the first longitudinal brain structural study in patients with endometriosis. We showed post-surgery that initial differences normalised to an extent in line with, but not directly correlated to, an improvement in clinical symptoms particularly dysmenorrhoea and anxiety. Taken together, our findings suggest that GM volume in women with chronic pelvic pain (with or without endometriosis) is dynamic and to an extent reversible. Importantly, these changes do not appear to be driven solely by the presence of endometriosis lesions, or to correlate with specific symptoms. Future work should explore whether similar normalisation occurs with hormonal and psychological interventions that also improve symptomatology and quality of life.

## Data Availability

All data produced in the present study are available upon reasonable request to the authors

## Acknowledgements

The authors wish to extend their warmest thanks to all the patients and controls who participated in this study for their time, trust, and commitment. We would also like to thank the FMRIB and AVIC’s IT and radiographer teams, especially David Flitney, for their technical support. We also gratefully acknowledge the valuable contributions of Drs. Danielle Perro, Matthew Webster and Adam Steel, as well as Professor Mark Jenkinson, to this study. G.D. was supported by a Wellcome Collaborative Award (215573/Z/19/Z). This research was supported by an Academy of Medical Sciences Starter Grant for Clinical Lecturers (cofunded by the Academy of Medical Sciences, Wellcome Trust, British Heart Foundation and Arthritis Research UK); and internal University of Oxford grants from the Medical Research Fund Start-up and the Clinical Academic Graduate School schemes.

