## Supplementary tables and figures for "Abnormal Grey Matter Volumes Associated with Pelvic Pain and Endometriosis: A Cross-Sectional and Pre-Post Surgery Longitudinal Voxel-Based Morphometric Study"

### *Supplementary Material*

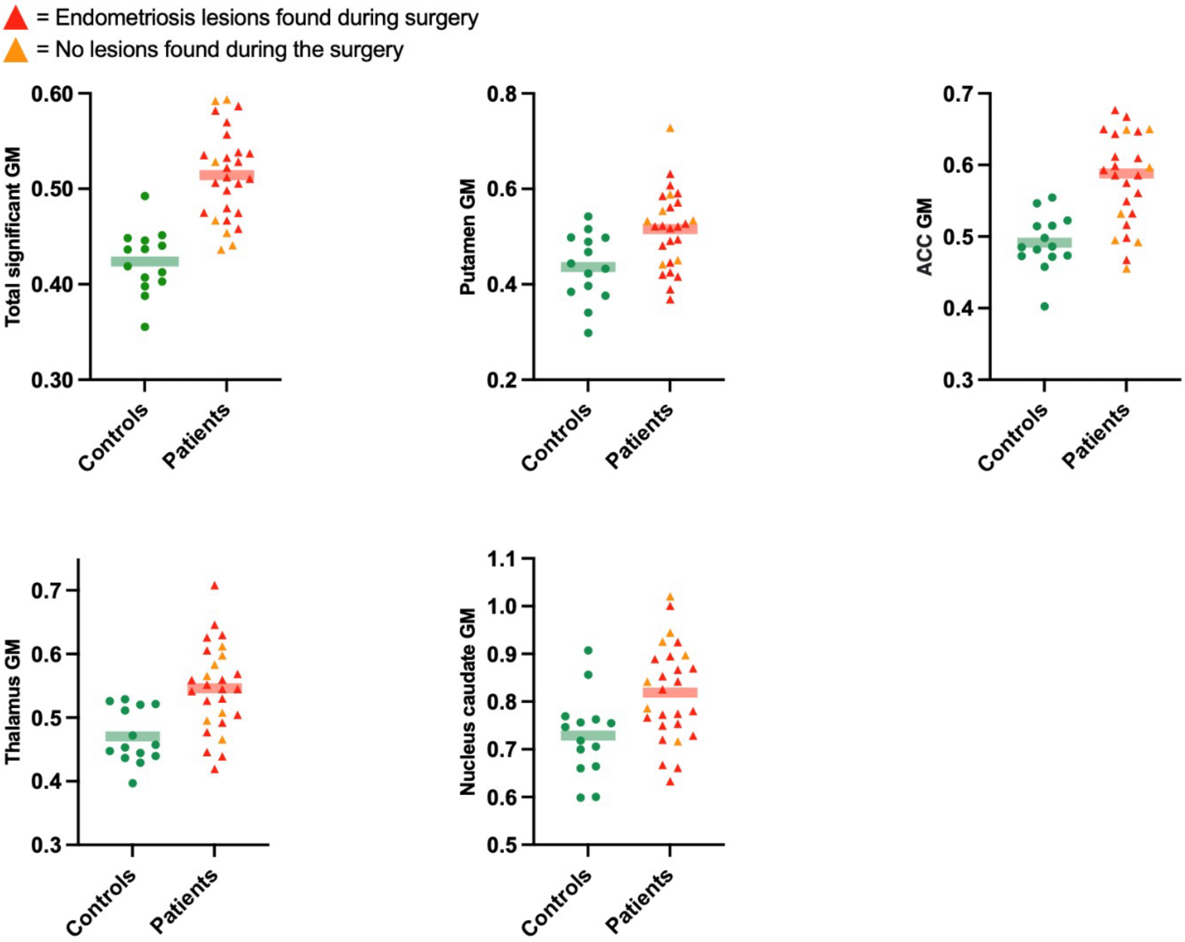



***Supplementary Figure 1: Cross-sectional suspected endometriosis group vs pain-free controls.*** *Only the second contrast (Patients GM > Controls), showing areas of higher GM volume in patients, produced significant results after correction for multiple comparisons. The total significant GM is composed of all significant GM differences between the patient and control cohorts, while the regions of interest were separately extracted for each region, here putamen, ACC, thalamus, and caudate nucleus. Patients that were found to have endometriosis denoted with red triangles, those with pain but no identifiable endometriosis during surgery are denoted with yellow triangles.*

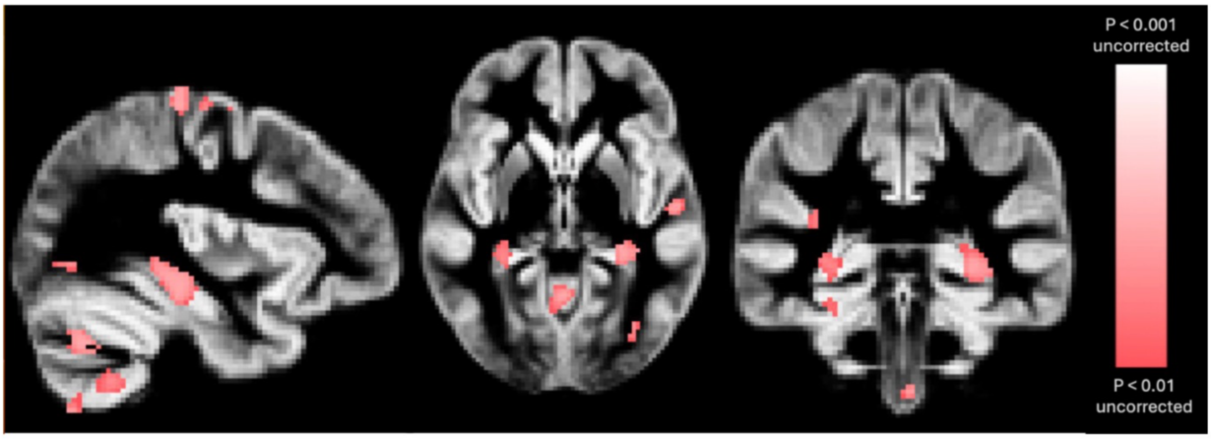



***Supplementary Figure 2: Trend results from the cross-sectional Voxel-based morphometry analysis between the suspected endometriosis group and controls.*** *The pink heat map denotes a trend for lower grey matter in patients. Results are uncorrected, and thresholded at* $p<0.01$ *(*$x=-34$*,* $y=-26$*,* $z=-2$*). Radiological convention.*

| *Demographics* | *No endometriosis<br>Pre-surgery* | *No endometriosis<br>Post-surgery* | *Endometriosis<br>Pre-surgery* | *Endometriosis<br>Post-surgery* | *No endometriosis<br>pre/post surgery<br>P-value* | *Endometriosis<br>pre/post surgery<br>P-value* |
| --- | --- | --- | --- | --- | --- | --- |
| Age (years) | 39.7 ± 5.5 | N/A | 32.7 ± 4.3 | N/A | N/A | N/A |
| Pain duration (months)[◊] | 66 ± 87 (12 - 168) | N/A | 84 ± 95 (4 - 252) | N/A | N/A | N/A |
| The interval between first and second MRI (days) | 259 ± 51 (214 - 314) | N/A | 298 ± 118[◊] (184 - 595) | | N/A | N/A |
| Endometriosis identified during surgery (%) | N/A | 0 | N/A | 100 | N/A | N/A |
| Positivity about surgery | 7.0 ± 8.0[◊] (4 - 7) | 0.0 ± 7.8 (-9 - 5) | 7.0 ± 6.0[◊] (-5 - 10) | 9.5 ± 5.0[◊] (0 - 10) | 0.285[‡] | 0.481[‡] |
| *Clinical variables* | | | | | | |
| NRS Dysmenorrhoea | 7.2 ± 2.3 (5 - 9) | 5.5 ± 0.7 (5 - 6) | 8.1 ± 1.7 (5 - 10) | 5.0 ± 6.2[◊] (0 - 10) | 0.293 | 0.012‡ |
| NRS Non-cyclical pain | 5.0 ± 2.6 (2 - 7) | 5.3 ± 3.1 (2 - 8) | 2.9 ± 1.9 (0 - 5) | 1.0 ± 5.5[◊] (0 - 8) | 0.914 | 0.309‡ |
| NRS Dyspareunia | 4.3 ± 4.0 (0 - 8) | N/A⊥ | 5.5 ± 2.4 (1 - 9) | 3.9 ± 3.3 (0 - 8) | N/A⊥ | 0.244 |
| NRS Dyschezia | 4.3 ± 4.5 (0 - 9) | 7.0 ± 0.0[◊] (7)[⑀] | 4.2 ± 2.9 (0 - 8) | 1.0 ± 3.8[◊] (0 - 7) | 0.285[‡] | 0.092‡ |
| NRS Dysuria | 0 ± 0[◊] (0)[⑀] | 0 ± 0[◊] (0)[⑀] | 0 ± 0.8[◊] (0 - 5) | 0 ± 1.0[◊] (0 - 6) | 1.0[‡] | 0.157[‡] |
| NRS Current pain | 3.0 ± 2.6 (0 - 5) | 2.0 ± 2.6 (0 - 5) | 4.2 ± 2.5 (1 - 9) | 0 ± 5.75[◊] (0 - 8) | 0.580[‡] | 0.073[‡] |
| NRS Strongest pain | 9.0 ± 1.0 (8 - 10) | 7.0 ± 1.0 (6 - 8) | 8.3 ± 1.6 (5 - 10) | 5.7 ± 3.4 (0 - 10) | 0.184 | 0.029 |
| NRS Average pain | 6.0 ± 0.0[◊] (6)[⑀] | 5.0 ± 2.6 (2 - 7) | 5.1 ± 2.0 (2 - 9) | 3.5 ± 2.9 (0 - 8) | 0.655[‡] | 0.022 |
| McGill Pain Questionnaire sensory subscale | 26.0 ± 3.6 (22 - 29) | 16.0 ± 7.0 (8 - 21) | 16.9 ± 5.9 (9 - 26) | 13.3 ± 10.7 (0 - 28) | 0.038 | 0.226 |
| McGill Pain Questionnaire affective subscale | 7.7 ± 1.5 (6 - 9) | 5.0 ± 1.0 (4 - 6) | 5.3 ± 4.2 (0 - 11) | 3.0 ± 10.0[◊] (0 - 12) | 0.184 | 0.445[‡] |
| McGill Pain Questionnaire total | 33.7 ± 3.2 (30 - 36) | 21.0 ± 7.9 (12 - 27) | 22.2 ± 9.5 (9 - 37) | 17.6 ± 14.9 (0 - 38) | 0.049 | 0.261 |

| | | | | | | |
|---|---|---|---|---|---|---|
| *PainDETECT* | *11.3 ± 4.9 (8 - 17)* | *6.0 ± 2.7 (4 - 9)* | *12.0 ± 8.4 (2 - 27)* | *11.6 ± 10.0 (-1 - 27)* | *0.057* | *0.874* |
| *Beck depression inventory* | *15.3 ± 1.2 (14 - 16)* | *14.7 ± 2.3 (12 - 16)* | *14.3 ± 9.2 (1 - 32)* | *12.1 ± 11.3 (0 - 30)* | *0.742* | *0.289* |
| *State anxiety* | *44.3 ± 10.1 (35 - 55)* | *37.3 ± 4.7 (32 - 41)* | *41.9 ± 12.1 (20 - 61)* | *36.0 ± 12.9 (20 - 58)* | *0.261* | *0.023* |
| *Trait anxiety* | *51.8 ± 13.6 (36 - 60)* | *46.3 ± 8.3 (37 - 53)* | *47.3 ± 12.4 (27 - 66)* | *40.6 ± 14.5 (22 - 58)* | *0.265* | *0.008* |
| *Pain catastrophizing* | *29.0 ± 13.0 (14 - 37)* | *19.0 ± 13.1 (5 - 31)* | *22.4 ± 13.3 (8 - 49)* | *17.4 ± 17.4 (0 - 47)* | *0.090* | *0.346* |
| *Pain Vigilance and awareness questionnaire* | *48.7 ± 10.2 (37 - 56)* | *34.7 ± 11.0 (22 - 42)* | *43.2 ± 12.7 (29 - 67)* | *33.6 ± 17.6 (6 - 60)* | *0.312* | *0.165* |
| *Short Form-8* | *10.0 ± 3.0[◊] (10 - 16)* | *19.0 ± 4.6 (15 - 24)* | *16.2 ± 7.6 (3 - 28)* | *23.7 ± 8.5 (13 - 34)* | *0.102[‡]* | *0.008* |

*◊= non-normally distributed data shown as median and Interquartile Range*

*() = min to max range*

*‡ p-value from a Wilcoxon signed rank test*

*[ᔑ] Participant all had same value*

*⊥Values were recorded either as missing or as indicating that the participant had not engaged in sexual intercourse following the surgery.*

***Supplementary Table 1:*** *Columns one and two present data for participants in whom no endometriosis was found during laparoscopic surgery (n = 3), while column three and four, show data for participants with confirmed endometriosis (n = 10). Columns five and six, display the difference between the pre-surgical and post-surgical mean scores, representing the differential change across time points. In the final columns, pre- and post-surgical comparisons were conducted using either paired samples t-tests or Wilcoxon signed-rank tests, as appropriate*

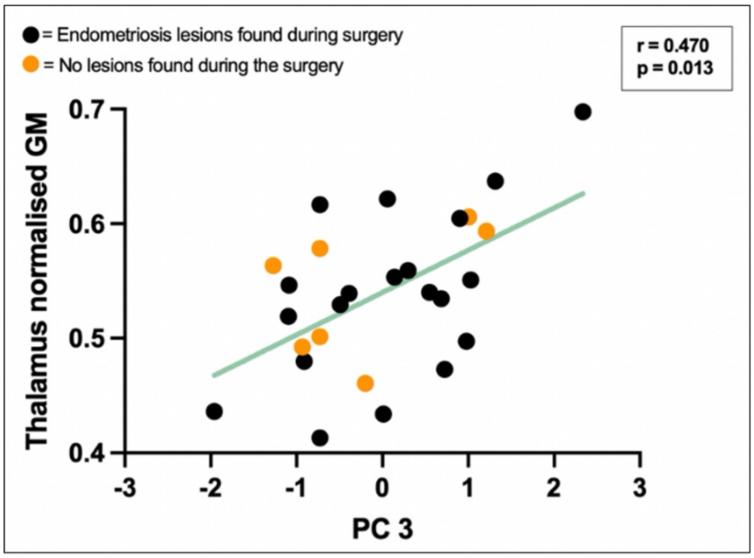


***Supplementary Figure 3: Correlation between principal component (PC) 3 and significant grey matter (GM) results in the suspected endometriosis group.*** *X-axis shows individual weightings for PC 3, consisting of pain duration and pain vigilance/awareness from the PC analysis with questionnaire scores. The Y-axis shows GM values corresponding to each suspected endometriosis participant’s normalised GM (in arbitrary units) extracted from areas of significant differences in the thalamus, as identified during the group comparison with controls. This positive correlation with bilateral thalamus ($r = 0.470$, $p = 0.013$) did not survive Bonferroni correction ($p>0.05/6$).*

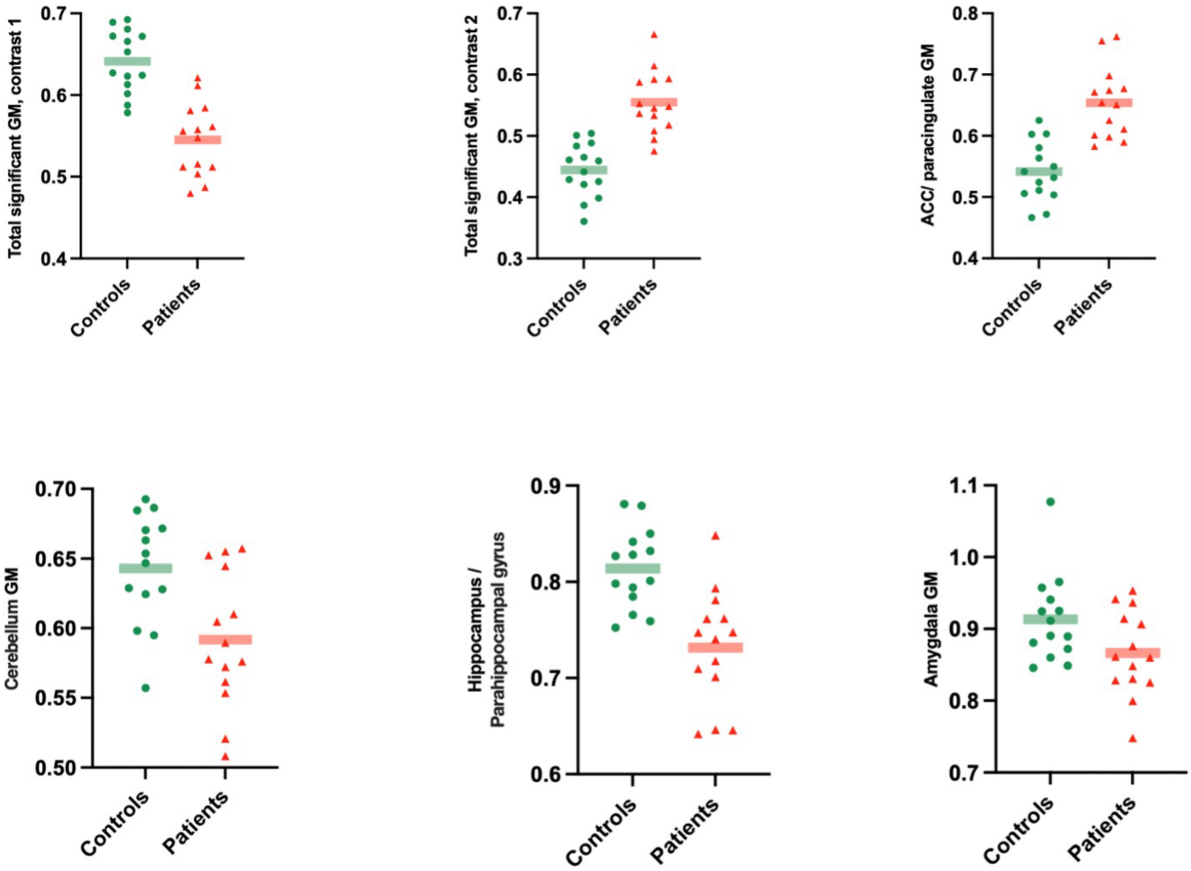


***Supplementary Figure 4: Cross-sectional confirmed endometriosis group vs pain-free controls.*** *Both contrast 1 (Controls GM > patients) and contrast 2 (Patients GM > controls) produced significant results after correction for multiple comparisons. The total significant GM are all the areas of significant GM differences between the patient and control cohorts. Region of interest areas, here amygdala, hippocampus and parahippocampal gyrus, cerebellum, ACC and paracingulate gyrus were all significant areas extracted separately.*

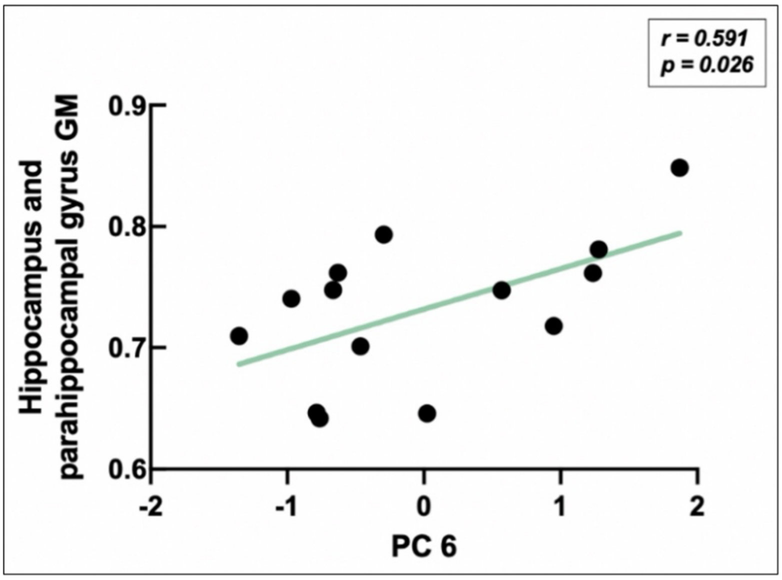


***Supplementary Figure 5: Correlation between principal component (PC) 6 and significant grey matter (GM) results in the confirmed endometriosis group.*** *PC 6 mainly consisted of pain duration and dysuria from the principal component analysis on questionnaire scores. Y-axis shows GM values corresponding to each confirmed endometriosis patient’s mean normalised GM (in arbitrary units) in the hippocampus and parahippocampal gyrus as identified during the group comparison with controls. This positive correlation with the bilateral hippocampus and parahippocampal gyrus (*$r = 0.591$*,* $p = 0.026$*) did not survive Bonferroni correction (*$p>0.05/6$*).*

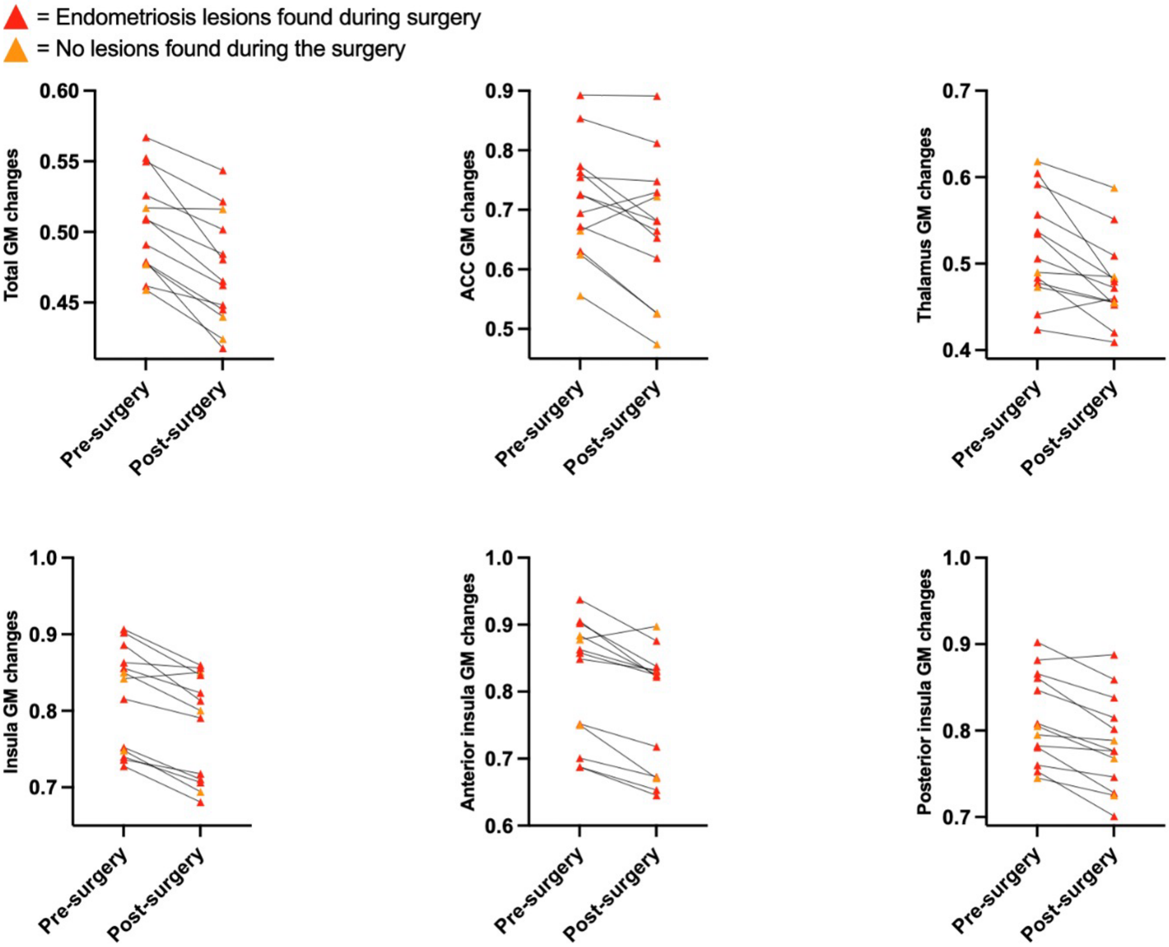


***Supplementary Figure 6: Significant GM changes in the longitudinal group.*** *Normalised GM volume pre- and post-surgery from the areas showing significant changes. Total GM changes include all the areas of significant GM changes that showed volumetric decreases post-surgery. Patients that were found to have endometriosis denoted with red triangles, those with pain but no identifiable endometriosis during surgery are denoted with yellow triangles.*

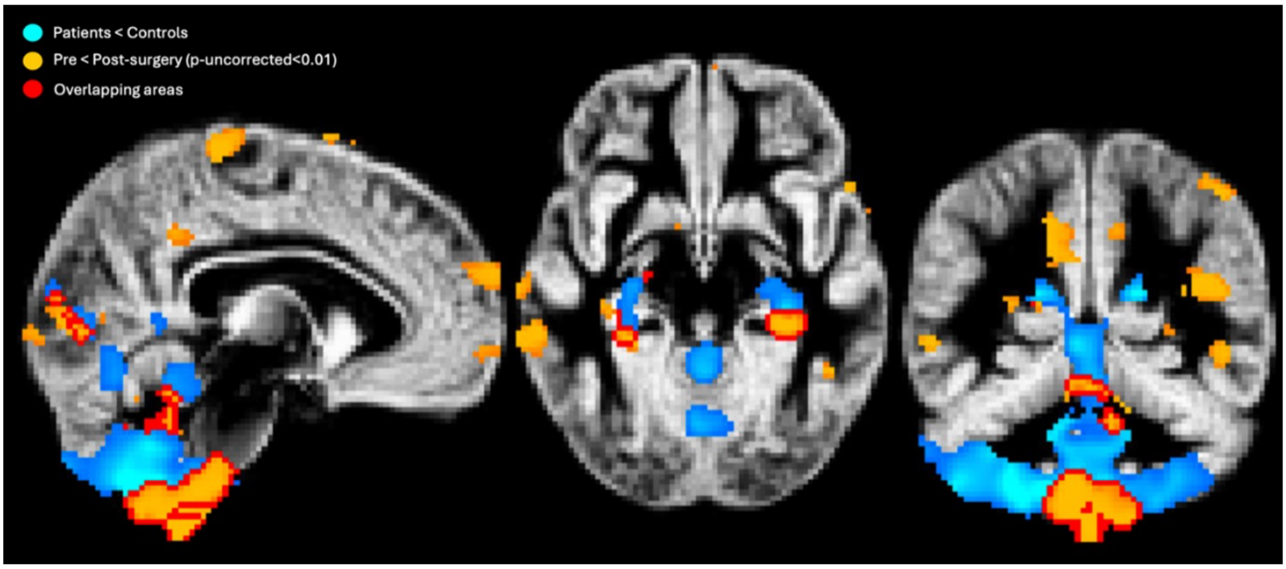


***Supplementary Figure 7: The brain regions where grey matter (GM) increased post-surgery (p-uncorrected<0.01) overlap with areas of lower GM at baseline in the confirmed endometriosis group.*** *Lower grey matter in confirmed endometriosis patients from the cross-sectional analysis (heat map in light blue) overlapped with several areas of the hippocampus, parahippocampal gyrus, rostral ventromedial medulla and cerebellum bilaterally, where the volume was found to increase post-surgery (p-uncorrected<0.01; heat map in orange). Displayed at coordinates x = -6, y= -52, z= -12. Radiological convention.*
